# Associations and Discriminative Performance of Relative Fat Mass Compared with Body Mass Index for Cardiometabolic Risk Factors: Evidence from the Iran STEPS 2021 Survey

**DOI:** 10.64898/2026.12.16.26370711

**Authors:** Sarah Bostani, Ali Golestani, Iman Kiani, Shahrzad Mohseni, Samaneh Akbarpour, Ozra Tabatabaei-Malazy, Mahnaz Pejman Sani

## Abstract

**Background:** Relative fat mass (RFM) is a novel anthropometric measure of whole-body fat percentage. Although previous studies have suggested that RFM may perform similarly or better than body mass index (BMI) for cardiometabolic risk factors (CRFs), evidence from Iran remains limited. We assessed the associations of RFM with CRFs and its discriminative performance compared with BMI.

**Methods:** Data from the nationally representative Iran STEPwise Approach to NCD Risk Factor Surveillance (STEPS) 2021 survey were analyzed. Pearson’s correlation coefficient was used to assess the correlation between RFM and BMI. Associations of RFM and BMI with diabetes, hypertension, and dyslipidemia were evaluated using weighted logistic regression models, with restricted cubic splines used to examine non-linear associations. Discriminative performance was assessed using receiver operating characteristic curves, area under the curve (AUC), and Youden index-derived optimal cut-offs.

**Results:** Among 16,387 participants (54.4% female), the mean RFM was 35.2 (95% confidence interval: 35.0–35.4) overall, 41.8 (41.7–42.0) in females, and 27.3 (27.2–27.5) in males. RFM and BMI showed a moderate correlation in the overall population (R² = 0.57), which was stronger in males (R² = 0.75) than in females (R² = 0.69) (all p-value <0.001). Both RFM and BMI showed significant positive, non-linear associations with CRFs, with no meaningful differences between them. RFM demonstrated higher AUC than BMI for diabetes (females: 0.71 vs 0.64; males: 0.69 vs 0.64) and hypertension (females: 0.71 vs 0.63, males: 0.69 vs 0.63), while performance for dyslipidemia was similar (AUC ≈ 0.66). Optimal RFM cut-off values were 44.3 (diabetes) and 42.8 (hypertension) in females, and 29.5 and 28.1, respectively, in males.

**Conclusions:** RFM showed positive, non-linear associations with CRFs and better discrimination than BMI for diabetes and hypertension in both sexes. These cut-offs may support screening, particularly in low-resource settings, while accounting for sex, age, and educational differences.

## Introduction

Cardiovascular diseases (CVDs) remain the leading cause of the global burden of disease as of 2023[1]. Among metabolic, behavioral, and environmental risk factors, metabolic risk factors— including high blood pressure, elevated low-density lipoprotein cholesterol (LDL-C), and high fasting plasma glucose—contribute the largest attributable burden of CVD worldwide[1]. The global prevalence of hypertension is approximately 30% and has not significantly changed over the past three decades[2]. In contrast, the prevalence of diabetes has increased from about 7% in 1990 to 14% in 2022, and the CVD burden attributable to high LDL-C has increased by almost 1.5-fold to 87.7 million during this period[3, 4]. In Iran, similar to global trends, hypertension, diabetes, and elevated LDL-C are highly prevalent. Although the average levels of blood pressure have remained relatively stable over time, the prevalence of hypertension reached 32% in 2021[5, 6]. The prevalence of diabetes has shown an increasing trend and reached 14% in 2021[7, 8]. Furthermore, the prevalence of dyslipidemia in Iran was estimated to be approximately 81% in 2021[9]. Considering these findings, Iran has a high prevalence of cardiometabolic risk factors (CRFs), which may contribute to an increased future burden of CVDs.

Previous studies have shown that the prevention of hypertension, diabetes, and dyslipidemia can significantly reduce the risk of CVDs[10]. However, the detection and screening of these conditions require and laboratory tests, which may not be available in all primary healthcare settings, especially in resource-limited areas. Therefore, the use of simple anthropometric indices could be considered a practical and cost-effective strategy for screening CRFs[11]. Obesity, defined as the excessive accumulation of body fat, is one of the main risk factors for CVDs and is strongly associated with CRFs[12]. Although body mass index (BMI) is widely used for the assessment of body fat, it has limited accuracy in estimating body fat percentage[13]. In addition, BMI alone cannot adequately reflect body fat distribution and muscle mass and therefore may not fully represent an individual’s risk of developing cardiometabolic diseases. Currently, dual-energy X-ray absorptiometry (DXA) is considered the gold standard for body composition assessment. However, DXA scanning requires advanced equipment and infrastructure and is not widely accessible[14]. In 2018, Woolcott and Bergman proposed an equation to estimate relative fat mass (RFM) as a measure of whole-body fat percentage[13]. They reported that RFM had a stronger correlation with DXA results compared to BMI across both sexes and different ethnic groups. The RFM formula, based on waist circumference, height, and sex, is simple to calculate and may be suitable for large-scale screening. Recent evidence from 82 low- and middle-income countries also suggests that RFM may outperform BMI in classifying diabetes, particularly among individuals without obesity[15]. However, no previous study has evaluated its association with CRFs in a nationally representative Iranian population.

In the present study, we aim to investigate the association between RFM and CRFs, including hypertension, diabetes, and lipid disorders, using data from the national STEPwise Approach to NCD Risk Factor Surveillance (STEPS) 2021 survey. We further compared these associations with those observed for BMI and assessed the discriminative performance of RFM for classifying CRFs and compared with that of BMI. The findings of this nationally representative study may support the use of a more accurate anthropometric index in national clinical guidelines and assist physicians and healthcare providers, especially in low-resource settings, for early screening and assessment of CRFs in the patients.

## Methods

### Study design and participants

The STEPS 2021 survey protocol and detailed methodology have been described elsewhere[16]. Briefly, data collection was conducted in three steps: (1) questionnaire-based assessment, (2) anthropometric measurements, and (3) laboratory evaluations. Sampling was performed using a systematic cluster sampling method within each province, proportional to population size. Of the estimated sample size (28,821), 27,874 participated in the first step and completed the questionnaire. Anthropometric measurements were obtained for 27,745 participants, and 18,119 individuals provided laboratory samples. While the first two steps included all adults aged ≥18 years, the third step was limited to participants aged ≥25 years. Individuals with psychological conditions preventing questionnaire completion, those unable to undergo physical or laboratory assessments due to physical limitations, and pregnant women were excluded[16].

For the present analysis, we initially restricted the sample to participants who completed all three steps, as the definition of several variables relied on laboratory data. Participants with missing data on RFM (the primary exposure) were subsequently excluded. In further steps, individuals with incomplete data on outcomes or covariates were removed, resulting in a final analytic sample of 16,387 participants with complete data for all variables included in this study (Figure 1).

**Figure 1.**
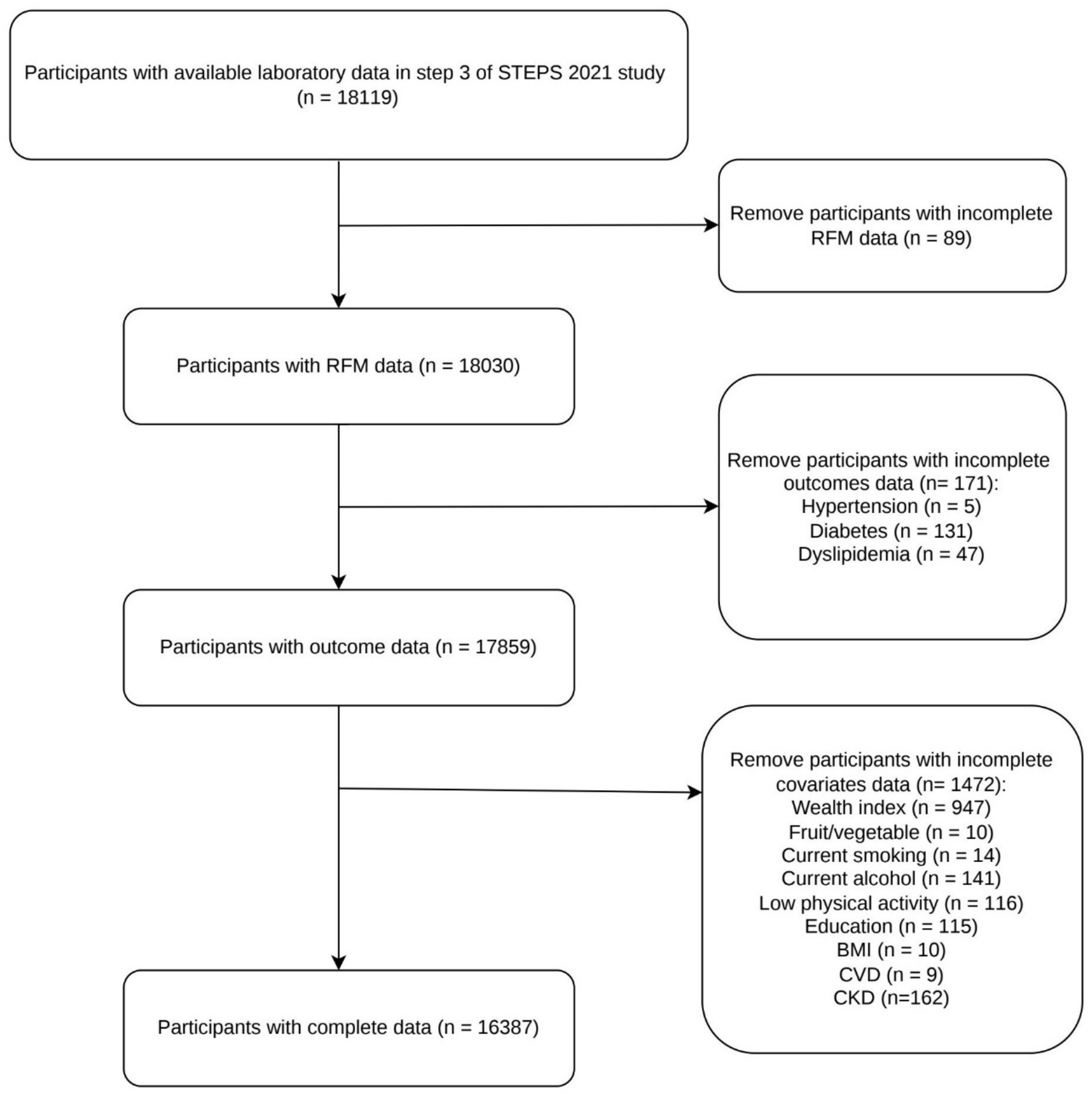
Flowchart of included participants.

### Data collection

In the first step of the STEPS survey, data were collected using a structured questionnaire covering demographic characteristics, dietary habits, medical history, physical activity, tobacco and alcohol use, and household assets. In the second step, anthropometric and clinical measurements were obtained, including height, weight, waist circumference, and blood pressure. Height was measured using a standard meter, with participants standing upright against a wall with heels, hips, and head aligned. Weight was recorded using a calibrated digital scale (Inofit), with participants wearing light clothing and no footwear. Waist circumference was measured at the midpoint between the lowest rib and the iliac crest, approximately at the level of the umbilicus. Blood pressure was measured after participants rested in a seated position for 15 minutes. Three measurements were taken at three-minute intervals using a standard Beurer sphygmomanometer, and the average of the second and third readings was considered as the final value. The third step involved laboratory assessments, including measurements of total serum cholesterol, high-density lipoprotein cholesterol (HDL-C), triglycerides, fasting plasma glucose (FPG), glycated hemoglobin (HbA1c), urine albumin, and urine creatinine. All samples were collected following standard protocols and transported and stored under cold-chain conditions before analysis at a central laboratory[16].

### Definition of variables

The primary exposure in this study was RFM, defined as:

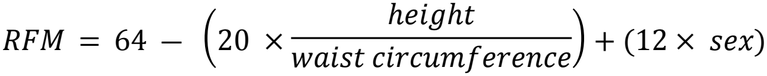

where height and waist circumference were measured in the same units (e.g., centimeters), and sex was coded as 0 for males and 1 for females[13]. BMI, used as the comparative exposure, was calculated as weight in kilograms (kg) divided by the square of height in meters (m²). Participants were categorized into quartiles (Q1–Q4) of RFM and BMI in the overall population as well as separately for males and females.

The study outcomes were cardiometabolic risk factors, including diabetes, hypertension, and lipid disorders. Diabetes was defined as fasting plasma glucose (FPG) ≥126 mg/dL, glycated hemoglobin (HbA1c) ≥6.5%, or self-reported current use of glucose-lowering medications [3]. Hypertension was defined as systolic blood pressure (SBP) ≥140 mmHg, diastolic blood pressure (DBP) ≥90 mmHg, or self-reported current use of antihypertensive medications [2]. Dyslipidemia was defined as either self-reported use of lipid-lowering medications or the presence of any abnormal lipid levels[9]. Abnormal lipid levels were defined as total cholesterol ≥200 mg/dL (hypercholesterolemia), triglycerides ≥150 mg/dL (hypertriglyceridemia), LDL-C ≥130 mg/dL (high LDL-C), or HDL-C <40 mg/dL in males and <50 mg/dL in females (low HDL-C), or non–HDL-C ≥160 mg/dL. LDL-C was calculated using the Friedewald formula, and non–HDL-C was obtained by subtracting HDL-C from total cholesterol[9].

Sociodemographic variables included sex, age (categorized as 25–39, 40–59, and ≥60 years), residency area (urban/rural), marital status (never married, married, divorced/widowed), education level, employment status, and wealth index. Education level was categorized based on years of schooling (0, 1–6, 7–11, and ≥12 years). Employment status was classified as employed, unemployed, retired, or unpaid work. The wealth index was derived using principal component analysis (PCA) based on household asset ownership questions and categorized into quintiles from the poorest (Q1) to the wealthiest (Q5)[16].

Behavioral variables included fruit and vegetable intake (sufficient intake defined as ≥5 servings per day) [17], physical inactivity (insufficient activity defined as <600 metabolic equivalent [MET]-minutes per week, assessed using the Global Physical Activity Questionnaire [GPAQ], version 2 [18]), current smoking, and alcohol use (defined as any tobacco or alcohol consumption within the past 12 months[19, 20]). In addition, a history of CVD (self-reported ever experience of stroke or ischemic heart disease) and chronic kidney disease (CKD; defined as an estimated glomerular filtration rate [eGFR] <60 mL/min/1.73 m² or a urine albumin-to-creatinine ratio [UACR] ≥30 mg/g[21]) were considered.

### Statistical Analysis

Descriptive results were reported as weighted means and prevalences with corresponding 95% confidence intervals (CIs). Non-overlapping 95% CIs were considered indicative of statistically significant differences. A detailed description of the weighting procedure for the STEPS 2021 survey is provided elsewhere[16]. Briefly, sampling weights were constructed in four stages: (1) adjustment for overall non-response, (2) adjustment for step-specific non-response, (3) weighting based on age, sex, and area distribution within each province, and (4) final adjustment incorporating all previous weightings. All analyses were performed in the overall population and separately for female and male subgroups, as sex is incorporated into the calculation of RFM.

To assess the association of RFM and BMI with cardiometabolic outcomes, a series of weighted logistic regression models were performed: Model 1 (crude/unadjusted), Model 2 (adjusted for age [continuous] and sex), Model 3 (additionally adjusted for sociodemographic variables), Model 4 (further adjusted for behavioral variables), and Model 5 (fully adjusted model including sociodemographic, behavioral, and comorbid conditions). In the fully adjusted models, when a given outcome was analyzed (e.g., diabetes), other comorbidities (including hypertension, dyslipidemia, cardiovascular disease, and chronic kidney disease) were included as covariates. Analyses were conducted with RFM and BMI modeled both as continuous variables and as quartiles (Q1–Q4), with the first quartile used as the reference category. P-value for trend was calculated across quartiles. Results were presented as odds ratios (ORs) with corresponding 95% CIs.

Non-linear associations between RFM, BMI, and outcomes were evaluated using restricted cubic spline (RCS) regression within the fully adjusted models. The rcssci package in R was used for this analysis[22]. By default, this package fits models with 3 to 7 knots, and the model with the lowest Akaike Information Criterion (AIC) was selected as the final model and visualized. The overall p-value indicates the presence of any association, while the non-linearity p-value assesses departure from linearity. The correlation between RFM and BMI was assessed using Pearson’s correlation coefficient. Finally, to compare the discriminative performance of RFM and BMI for each outcome, receiver operating characteristic (ROC) curves were constructed and the area under the curve (AUC) was calculated and compared using DeLong’s test[23]. Optimal cut-off values for RFM and BMI were determined using Youden’s index (sensitivity + specificity − 1)[24]. An AUC <0.70 was considered to indicate poor or clinically unacceptable discriminatory ability[25].

All analyses were performed using R software version 4.4.0. All statistical tests were two-sided, and p-values <0.05 were considered statistically significant.

### Ethics Statements

Ethical approval for this study was obtained from the Ethics Committee of the Endocrine and Metabolism Research Institute, Tehran University of Medical Sciences, Tehran, Iran (Ethics ID: IR.TUMS.EMRI.REC.1404.018). The study was conducted in accordance with the Declaration of Helsinki. All participants were informed about the objectives and procedures of the survey before participation. Participation was entirely voluntary, and written informed consent was obtained from all participants or, where applicable, from their legal guardians. The authors analyzed de-identified data, with participants identified solely by study identification numbers. Access to the data for analysis was granted following ethics approval in August 2026.

## Results

### Baseline characteristics

Of the 16,387 included participants, the mean age was 48.5 years (95% CI: 48.1–48.8), and 54.4% were female. Most participants resided in urban areas (75.6%), and 40.4% had completed at least 12 years of schooling. The prevalence of hypertension and diabetes in the overall population was 35.3% (95% CI: 34.2–36.3) and 18.6% (95% CI: 17.7–19.5), respectively. Similar prevalences were observed in both males and females. In contrast, the overall prevalence of dyslipidemia was 80.1% (79.4–81.2), which was higher in females (84.4% [95% CI: 83.3–85.4]) than in males (75.5% [74.1–76.8]). Detailed baseline characteristics of the study population are presented in Supplementary Table 1.

### Distribution of RFM and BMI across population subgroups

Table 1 presents the mean RFM and BMI across different population subgroups. The mean RFM in the overall population was 35.2 (95% CI: 35.0–35.4), while it was 41.8 (41.7–42.0) in females and 27.3 (27.2–27.5) in males. The mean BMI was 27.4 (27.3–27.5) in the overall population, 28.4 (28.2–28.5) in females, and 26.3 (26.2–26.5) in males. The mean RFM increased with age, from 33.1 (32.8–33.4) in the 25–39 years age group to 36.6 (36.2–37.0) in participants aged ≥60 years in the overall population, with a similar pattern observed in both sexes. No significant difference in RFM was observed between urban and rural residents. However, individuals with lower education levels had higher mean RFM (39.3 [95% CI: 38.9–39.7]) compared with those with ≥12 years of education (33.2 [32.9–33.5]), and this pattern was consistent in both males and females.

**Table 1.** Mean relative fat mass (RFM) and body mass index (BMI) across different population subgroups.

|  |  | Overall |  | Females |  | Males |  |
| Variable | Category | RFM Mean (95% CI) | BMI Mean (95% CI) | RFM Mean (95% CI) | BMI Mean (95% CI) | RFM Mean (95% CI) | BMI Mean (95% CI) |
|---|---|---|---|---|---|---|---|
| Total | - | 35.22 (35.03-35.41) | 27.43 (27.32 - 27.54) | 41.82 (41.66-41.97) | 28.36 (28.2-28.52) | 27.33 (27.18-27.48) | 26.32 (26.18-26.46) |
| Age groups (years) | 25-39 | 33.1 (32.79-33.4) | 26.34 (26.14-26.53) | 39.1 (38.84-39.36) | 26.72 (26.44-26.99) | 25.63 (25.35-25.91) | 25.86 (25.6-26.13) |
|  | 40-59 | 36.03 (35.75-36.3) | 28.2 (28.04-28.37) | 42.65 (42.45-42.86) | 29.4 (29.15-29.65) | 27.63 (27.41-27.85) | 26.69 (26.49-26.89) |
|  | ≥ 60 | 36.62 (36.21-37.03) | 27.51 (27.29-27.74) | 44.17 (43.88-44.46) | 28.71 (28.39-29.04) | 28.88 (28.59-29.18) | 26.28 (26.01-26.55) |
| Area residency | Rural | 34.82 (34.52-35.13) | 26.74 (26.58-26.91) | 42.1 (41.88-42.32) | 27.85 (27.62-28.09) | 26.3 (26.04-26.56) | 25.44 (25.23-25.66) |
|  | Urban | 35.35 (35.12-35.58) | 27.65 (27.52-27.79) | 41.73 (41.54-41.92) | 28.52 (28.32-28.72) | 27.65 (27.47-27.84) | 26.61 (26.44-26.78) |
| Education (years of school) | 0 | 39.27 (38.87-39.67) | 27.54 (27.28-27.8) | 43.88 (43.6-44.15) | 28.36 (28.03-28.69) | 28.16 (27.73-28.59) | 25.53 (25.16-25.9) |
|  | 1-6 | 37.02 (36.66-37.38) | 28.16 (27.96-28.36) | 43.4 (43.17-43.63) | 29.35 (29.09-29.6) | 28.06 (27.76-28.36) | 26.49 (26.21-26.77) |
|  | 7-11 | 33.94 (33.52-34.37) | 27.69 (27.4-27.98) | 41.82 (41.47-42.17) | 29.22 (28.73-29.71) | 26.83 (26.51-27.16) | 26.33 (26.03-26.64) |
|  | >12 | 33.23 (32.94-33.52) | 26.81 (26.64-26.98) | 39.58 (39.31-39.85) | 27.23 (26.96-27.5) | 27.01 (26.77-27.24) | 26.4 (26.19-26.61) |
| Marriage status | Single | 31.49 (30.82-32.16) | 25.27 (24.92-25.62) | 38.23 (37.62-38.84) | 25.49 (24.93-26.04) | 24.79 (24.28-25.31) | 25.05 (24.62-25.49) |
|  | Married | 34.94 (34.74-35.14) | 27.6 (27.47-27.72) | 41.94 (41.76-42.11) | 28.67 (28.48-28.86) | 27.57 (27.42-27.73) | 26.47 (26.33-26.62) |
|  | Divorced/widow | 40.87 (40.31-41.42) | 27.85 (27.54-28.17) | 43 (42.63-43.37) | 28.19 (27.85-28.53) | 27.43 (26.42-28.44) | 25.69 (24.87-26.51) |
| Employment status | Unemployed | 29.24 (28.52-29.96) | 25.46 (24.96-25.95) | 38.82 (37.56-40.09) | 25.78 (24.69-26.88) | 26.72 (26.11-27.33) | 25.37 (24.82-25.93) |
|  | Employed | 29.08 (28.85-29.31) | 26.42 (26.24-26.59) | 39.09 (38.7-39.49) | 26.84 (26.18-27.5) | 26.9 (26.73-27.07) | 26.32 (26.16-26.48) |
|  | Unpaid work | 41.99 (41.81-42.17) | 28.58 (28.42-28.74) | 42.28 (42.12-42.45) | 28.64 (28.47-28.8) | 26.15 (24.54-27.77) | 25.55 (24.52-26.57) |
|  | Retired | 31.22 (30.76-31.68) | 27.07 (26.77-27.37) | 42.43 (41.6-43.27) | 28.71 (27.88-29.53) | 29.14 (28.81-29.46) | 26.77 (26.45-27.08) |
| Wealth index | 1 (poorest) | 35.57 (35.11-36.02) | 26.65 (26.34-26.97) | 42.03 (41.67-42.4) | 27.7 (27.23-28.16) | 26.33 (25.95-26.71) | 25.18 (24.84-25.52) |
|  | 2 | 35.7 (35.27-36.12) | 27.41 (27.16-27.66) | 41.83 (41.46-42.2) | 28.5 (28.17-28.84) | 26.91 (26.49-27.33) | 25.83 (25.51-26.16) |
|  | 3 | 35.36 (34.99-35.73) | 27.6 (27.4-27.81) | 42.47 (42.17-42.77) | 28.72 (28.42-29.02) | 27.71 (27.43-28) | 26.4 (26.15-26.66) |
|  | 4 | 35.1 (34.71-35.48) | 27.71 (27.5-27.91) | 41.92 (41.61-42.23) | 28.61 (28.32-28.9) | 27.68 (27.39-27.97) | 26.72 (26.44-27) |
|  | 5 (wealthiest) | 34.45 (34.01-34.88) | 27.75 (27.5-28.01) | 40.9 (40.55-41.26) | 28.33 (27.94-28.72) | 27.72 (27.4-28.04) | 27.15 (26.83-27.47) |
| Sufficient fruit/vegetable consumption | No | 35.1 (34.9-35.31) | 27.34 (27.22-27.46) | 41.78 (41.61-41.95) | 28.28 (28.1-28.46) | 27.17 (27.01-27.33) | 26.22 (26.07-26.37) |
|  | Yes | 35.97 (35.54-36.41) | 28.05 (27.79-28.31) | 42.06 (41.7-42.42) | 28.87 (28.51-29.23) | 28.3 (27.87-28.73) | 27.01 (26.65-27.37) |
| Insufficient physical activity | No | 33.64 (33.4-33.89) | 27.06 (26.93-27.19) | 41.63 (41.43-41.84) | 28.19 (27.99-28.39) | 27.04 (26.85-27.23) | 26.13 (25.97-26.3) |
|  | Yes | 37.08 (36.8-37.36) | 27.87 (27.68-28.06) | 41.97 (41.75-42.2) | 28.5 (28.25-28.75) | 27.84 (27.58-28.09) | 26.68 (26.43-26.93) |
| Current smoking | No | 36.19 (35.99-36.39) | 27.64 (27.52-27.77) | 41.81 (41.65-41.97) | 28.36 (28.19-28.53) | 27.53 (27.36-27.7) | 26.54 (26.38-26.69) |
|  | Yes | 29.47 (29.06-29.88) | 26.18 (25.92-26.45) | 42.03 (41.42-42.65) | 28.33 (27.7-28.96) | 26.74 (26.42-27.06) | 25.72 (25.42-26.01) |
| Current alcohol Consumption | No | 35.48 (35.29-35.67) | 27.46 (27.34-27.57) | 41.83 (41.68-41.99) | 28.36 (28.19-28.52) | 27.37 (27.21-27.53) | 26.31 (26.17-26.45) |
|  | Yes | 28.25 (27.6-28.9) | 26.73 (26.25-27.22) | 40.26 (38.55-41.97) | 28.52 (26.93-30.1) | 26.68 (26.16-27.2) | 26.5 (26-27.01) |
| Hypertension | No | 33.92 (33.7-34.14) | 26.59 (26.46-26.72) | 40.47 (40.28-40.65) | 27.43 (27.24-27.63) | 26.26 (26.08-26.44) | 25.61 (25.45-25.78) |
|  | Yes | 37.61 (37.29-37.92) | 28.97 (28.79-29.16) | 44.23 (44.01-44.45) | 30.01 (29.74-30.28) | 29.34 (29.11-29.57) | 27.68 (27.44-27.91) |
| Cardiovascular disease | No | 35.12 (34.92-35.31) | 27.33 (27.21-27.44) | 41.62 (41.46-41.78) | 28.24 (28.07-28.41) | 27.07 (26.91-27.23) | 26.2 (26.05-26.34) |
|  | Yes | 36.31 (35.68-36.95) | 28.55 (28.2-28.9) | 44.41 (43.88-44.95) | 29.86 (29.27-30.46) | 29.52 (29.09-29.94) | 27.44 (27.06-27.83) |
| Diabetes | No | 34.54 (34.34-34.74) | 27 (26.88-27.12) | 41.15 (40.99-41.32) | 27.88 (27.7-28.06) | 26.81 (26.65-26.98) | 25.97 (25.82-26.12) |
|  | Yes | 38.18 (37.73-38.64) | 29.34 (29.09-29.59) | 44.57 (44.25-44.9) | 30.36 (30.01-30.71) | 29.7 (29.36-30.05) | 27.98 (27.65-28.31) |
| Dyslipidemia | No | 31.51 (31.09-31.93) | 25.31 (25.08-25.53) | 39.68 (39.29-40.06) | 26.46 (26.12-26.81) | 25.3 (24.96-25.64) | 24.43 (24.15-24.7) |
|  | Yes | 36.13 (35.92-36.34) | 27.95 (27.83-28.08) | 42.22 (42.05-42.39) | 28.71 (28.53-28.89) | 27.98 (27.82-28.14) | 26.94 (26.79-27.09) |
| Hypertriglyceridemia | No | 34.36 (34.11-34.6) | 26.4 (26.27-26.53) | 40.59 (40.39-40.79) | 27.29 (27.11-27.47) | 26.17 (25.96-26.38) | 25.23 (25.05-25.41) |
|  | Yes | 36.29 (36-36.58) | 28.71 (28.53-28.89) | 43.51 (43.29-43.73) | 29.82 (29.54-30.1) | 28.6 (28.39-28.8) | 27.53 (27.34-27.73) |
| Hypercholesterolemia | No | 34.15 (33.93-34.37) | 26.93 (26.81-27.06) | 40.97 (40.78-41.16) | 27.85 (27.66-28.03) | 26.8 (26.62-26.98) | 25.95 (25.79-26.11) |
|  | Yes | 37.66 (37.32-38) | 28.57 (28.35-28.79) | 43.48 (43.23-43.73) | 29.36 (29.06-29.67) | 28.76 (28.51-29.01) | 27.36 (27.1-27.62) |
| High LDL-C | No | 34.37 (34.16-34.59) | 27.03 (26.91-27.14) | 41.12 (40.94-41.3) | 27.9 (27.73-28.07) | 26.88 (26.7-27.05) | 26.06 (25.9-26.22) |
|  | Yes | 37.58 (37.21-37.95) | 28.56 (28.3-28.82) | 43.53 (43.26-43.81) | 29.49 (29.12-29.86) | 28.78 (28.51-29.04) | 27.19 (26.91-27.46) |
| Low HDL-C | No | 32.44 (32.09-32.78) | 25.85 (25.68-26.03) | 40.57 (40.26-40.87) | 26.99 (26.71-27.26) | 25.96 (25.7-26.22) | 24.95 (24.73-25.17) |
|  | Yes | 36.38 (36.16-36.6) | 28.09 (27.95-28.22) | 42.21 (42.03-42.39) | 28.79 (28.6-28.99) | 28.08 (27.9-28.26) | 27.09 (26.92-27.26) |
| Chronic kidney disease | No | 34.94 (34.75-35.14) | 27.29 (27.17-27.41) | 41.5 (41.34-41.66) | 28.2 (28.03-28.38) | 27 (26.84-27.16) | 26.19 (26.04-26.33) |
|  | Yes | 37.28 (36.69-37.86) | 28.47 (28.15-28.8) | 44.26 (43.86-44.66) | 29.55 (29.08-30.02) | 29.56 (29.2-29.93) | 27.28 (26.89-27.68) |

RFM = Relative fat mass, BMI = body mass index; LDL-C: Low-density lipoprotein cholesterol, HDL-C: High-density lipoprotein cholesterol

Higher mean RFM was observed among individuals with diabetes (38.2 [95% CI: 37.7–38.6] vs 34.5 [34.3–34.7]), hypertension (37.6 [37.3–37.9] vs 33.9 [33.7–34.1]), and dyslipidemia (36.1 [35.9–36.3] vs 31.5 [31.1–31.9]) compared with those without these conditions, in the overall population, with similar patterns observed in both sexes. Additionally, mean RFM was higher among participants with all categories of lipid disorders. Detailed distributions of participant characteristics across RFM and BMI quartiles are presented in Supplementary Tables 2 to 7.

RFM and BMI showed a moderate correlation in the overall population (R² = 0.57, p < 0.001), which was stronger in males (R² = 0.75, p < 0.001) than in females (R² = 0.69, p < 0.001).

### Association of RFM and BMI with CRFs

Results from crude and multivariable-adjusted logistic regression models showed a positive association between both RFM and BMI and all outcomes in all populations (Tables 2, 3, 4). In the fully adjusted models, each one-unit increase in RFM was associated with higher odds ratio (OR) of diabetes (overall OR: 1.08 [95% CI: 1.06–1.09]; females: 1.07 [1.05–1.10]; males: 1.07 [1.05–1.10]), hypertension (overall: 1.10 [1.08–1.11]; females: 1.09 [1.07–1.11]; males: 1.11 [1.08–1.13]), and dyslipidemia (overall: 1.08 [1.07–1.10]; females: 1.06 [1.04–1.07]; males: 1.11 [1.09–1.13]). A similar pattern was observed for BMI, where each one-unit increase was associated with higher odds of diabetes (overall OR: 1.06 [1.05–1.08]; females: 1.05 [1.04–1.07]; males: 1.08 [1.06–1.10]), hypertension (overall: 1.09 [1.08–1.11]; females: 1.08 [1.06–1.10]; males: 1.11 [1.09–1.13]), and dyslipidemia (overall: 1.11 [1.09–1.12]; females: 1.07 [1.05–1.09]; males: 1.14 [1.12–1.17]). Similar associations were observed for other lipid disorders (Supplementary Tables 8, 9, 10).

**Table 2.** Association of relative fat mass (RFM) and body mass index (BMI) with cardiometabolic risk factor in overall population.

|  |  |  | Hypertension |  | Diabetes |  | Dyslipidemia |  |
|  | Variable | Category | OR | p-value | OR | p-value | OR | p-value |
|---|---|---|---|---|---|---|---|---|
| Crude | BMI | - | 1.1 (1.09-1.11) | <0.0001 | 1.09 (1.07-1.1) | <0.0001 | 1.13 (1.11-1.15) | <0.0001 |
|  | BMI quartiles | Q1 (ref) | - | - | - | - | - | - |
|  |  | Q2 | 1.41 (1.23-1.62) | <0.0001 | 1.59 (1.3-1.93) | <0.0001 | 2.22 (1.93-2.54) | <0.0001 |
|  |  | Q3 | 2.29 (2-2.62) | <0.0001 | 2.15 (1.79-2.58) | <0.0001 | 3.36 (2.85-3.97) | <0.0001 |
|  |  | Q4 | 3.51 (3.07-4.01) | <0.0001 | 3.76 (3.14-4.49) | <0.0001 | 4.08 (3.47-4.8) | <0.0001 |
|  | p-value for trend |  | <0.0001 |  | <0.0001 |  | <0.0001 |  |
|  | RFM | - | 1.05 (1.04-1.06) | <0.0001 | 1.05 (1.04-1.06) | <0.0001 | 1.06 (1.05-1.07) | <0.0001 |
|  | RFM quartiles | Q1 (ref) | - | - | - | - | - | - |
|  |  | Q2 | 2.37 (2.07-2.71) | <0.0001 | 2.31 (1.92-2.78) | <0.0001 | 1.85 (1.61-2.13) | <0.0001 |
|  |  | Q3 | 1.31 (1.13-1.51) | 0 | 1.41 (1.15-1.73) | 0.001 | 2.23 (1.92-2.6) | <0.0001 |
|  |  | Q4 | 4.21 (3.69-4.81) | <0.0001 | 3.78 (3.17-4.52) | <0.0001 | 4.07 (3.43-4.82) | <0.0001 |
|  | p-value for trend |  | <0.0001 |  | <0.0001 |  | <0.0001 |  |
| Model 1 (age sex adjusted) | BMI | - | 1.11 (1.09-1.12) | <0.0001 | 1.09 (1.07-1.1) | <0.0001 | 1.12 (1.1-1.14) | <0.0001 |
|  | BMI quartiles | Q1 (ref) | - | - | - | - | - | - |
|  |  | Q2 | 1.46 (1.24-1.71) | <0.0001 | 1.63 (1.32-2) | <0.0001 | 2.18 (1.91-2.51) | <0.0001 |
|  |  | Q3 | 2.43 (2.08-2.83) | <0.0001 | 2.17 (1.78-2.64) | <0.0001 | 3.19 (2.7-3.76) | <0.0001 |
|  |  | Q4 | 3.81 (3.25-4.48) | <0.0001 | 3.85 (3.18-4.66) | <0.0001 | 3.62 (3.08-4.26) | <0.0001 |
|  | p-value for trend |  | <0.0001 |  | <0.0001 |  | <0.0001 |  |
|  | RFM | - | 1.12 (1.1-1.14) | <0.0001 | 1.11 (1.09-1.13) | <0.0001 | 1.1 (1.08-1.11) | <0.0001 |
|  | RFM quartiles | Q1 (ref) | - | - | - | - | - | - |
|  |  | Q2 | 2.37 (2.01-2.81) | <0.0001 | 2.11 (1.73-2.57) | <0.0001 | 2.09 (1.79-2.43) | <0.0001 |
|  |  | Q3 | 3.81 (2.83-5.11) | <0.0001 | 3.39 (2.33-4.93) | <0.0001 | 3.8 (2.96-4.88) | <0.0001 |
|  |  | Q4 | 9.05 (6.63-12.34) | <0.0001 | 6.87 (4.64-10.17) | <0.0001 | 6.95 (5.23-9.25) | <0.0001 |
|  | p-value for trend |  | <0.0001 |  | <0.0001 |  | <0.0001 |  |
| Model 2 (sociodemographic adjustments) | BMI | - | 1.11 (1.09-1.12) | <0.0001 | 1.09 (1.07-1.1) | <0.0001 | 1.12 (1.1-1.14) | <0.0001 |
|  | BMI quartiles | Q1 (ref) | - | - | - | - | - | - |
|  |  | Q2 | 1.53 (1.3-1.8) | <0.0001 | 1.57 (1.27-1.94) | <0.0001 | 2.18 (1.9-2.51) | <0.0001 |
|  |  | Q3 | 2.54 (2.16-2.98) | <0.0001 | 2.06 (1.69-2.52) | <0.0001 | 3.18 (2.68-3.76) | <0.0001 |
|  |  | Q4 | 3.92 (3.32-4.63) | <0.0001 | 3.62 (2.98-4.4) | <0.0001 | 3.65 (3.08-4.31) | <0.0001 |
|  | p-value for trend |  | <0.0001 |  | <0.0001 |  | <0.0001 |  |
|  | RFM | - | 1.12 (1.1-1.13) | <0.0001 | 1.11 (1.09-1.13) | <0.0001 | 1.1 (1.08-1.11) | <0.0001 |
|  | RFM quartiles | Q1 (ref) | - | - | - | - | - | - |
|  |  | Q2 | 2.37 (2.01-2.81) | <0.0001 | 2.04 (1.67-2.5) | <0.0001 | 2.08 (1.78-2.43) | <0.0001 |
|  |  | Q3 | 3.77 (2.81-5.07) | <0.0001 | 3.19 (2.18-4.67) | <0.0001 | 3.72 (2.89-4.79) | <0.0001 |
|  |  | Q4 | 8.67 (6.34-11.86) | <0.0001 | 6.44 (4.33-9.57) | <0.0001 | 6.89 (5.14-9.25) | <0.0001 |
|  | p-value for trend |  | <0.0001 |  | <0.0001 |  | <0.0001 |  |
| Model 3 (sociodemographic + behavioral risk factors) | BMI | - | 1.11 (1.09-1.12) | <0.0001 | 1.08 (1.07-1.1) | <0.0001 | 1.12 (1.11-1.14) | <0.0001 |
|  | BMI quartiles | Q1 (ref) | - | - | - | - | - | - |
|  |  | Q2 | 1.52 (1.29-1.79) | <0.0001 | 1.58 (1.28-1.95) | <0.0001 | 2.2 (1.92-2.53) | <0.0001 |
|  |  | Q3 | 2.51 (2.14-2.95) | <0.0001 | 2.08 (1.7-2.54) | <0.0001 | 3.2 (2.7-3.79) | <0.0001 |
|  |  | Q4 | 3.89 (3.29-4.6) | <0.0001 | 3.61 (2.97-4.39) | <0.0001 | 3.64 (3.08-4.3) | <0.0001 |
|  | p-value for trend |  | <0.0001 |  | <0.0001 |  | <0.0001 |  |
|  | RFM | - | 1.12 (1.1-1.13) | <0.0001 | 1.11 (1.09-1.12) | <0.0001 | 1.1 (1.08-1.11) | <0.0001 |
|  | RFM quartiles | Q1 (ref) | - | - | - | - | - | - |
|  |  | Q2 | 2.37 (2.01-2.81) | <0.0001 | 2.03 (1.66-2.48) | <0.0001 | 2.08 (1.78-2.42) | <0.0001 |
|  |  | Q3 | 3.79 (2.82-5.09) | <0.0001 | 3.17 (2.17-4.63) | <0.0001 | 3.71 (2.88-4.78) | <0.0001 |
|  |  | Q4 | 8.66 (6.34-11.83) | <0.0001 | 6.37 (4.29-9.46) | <0.0001 | 6.83 (5.09-9.17) | <0.0001 |
|  | p-value for trend |  | <0.0001 |  | <0.0001 |  | <0.0001 |  |
| Model 4 (sociodemographic + behavioral risk factors + comorbidity) | BMI | - | 1.09 (1.08-1.11) | <0.0001 | 1.06 (1.05-1.08) | <0.0001 | 1.11 (1.09-1.12) | <0.0001 |
|  | BMI quartiles | Q1 (ref) | - | - | - | - | - | - |
|  |  | Q2 | 1.36 (1.16-1.61) | <0.0001 | 1.36 (1.1-1.67) | 0.004 | 2.12 (1.85-2.44) | <0.0001 |
|  |  | Q3 | 2.18 (1.85-2.57) | <0.0001 | 1.63 (1.33-2) | <0.0001 | 2.95 (2.49-3.5) | <0.0001 |
|  |  | Q4 | 3.17 (2.67-3.76) | <0.0001 | 2.64 (2.17-3.22) | <0.0001 | 3.08 (2.6-3.66) | <0.0001 |
|  | p-value for trend |  | <0.0001 |  | <0.0001 |  | <0.0001 |  |
|  | RFM | - | 1.1 (1.08-1.11) | <0.0001 | 1.08 (1.06-1.09) | <0.0001 | 1.08 (1.07-1.1) | <0.0001 |
|  | RFM quartiles | Q1 (ref) | - | - | - | - | - | - |
|  |  | Q2 | 2.05 (1.73-2.44) | <0.0001 | 1.58 (1.29-1.95) | <0.0001 | 1.86 (1.59-2.17) | <0.0001 |
|  |  | Q3 | 3.14 (2.34-4.21) | <0.0001 | 2.33 (1.6-3.39) | <0.0001 | 3.27 (2.53-4.23) | <0.0001 |
|  |  | Q4 | 6.5 (4.77-8.85) | <0.0001 | 3.97 (2.68-5.87) | <0.0001 | 5.31 (3.93-7.17) | <0.0001 |
|  | p-value for trend |  | <0.0001 |  | <0.0001 |  | <0.0001 |  |

RFM = Relative fat mass, BMI = body mass index, OR = odds ratio

**Table 3.** Association of relative fat mass (RFM) and body mass index (BMI) with cardiometabolic risk factor in female population.

|  |  |  | Hypertension |  | Diabetes |  | Dyslipidemia |  |
|  | Variable | Category | OR | p-value | OR | p-value | OR | p-value |
|---|---|---|---|---|---|---|---|---|
| Crude | BMI | - | 1.09 (1.08-1.11) | <0.0001 | 1.08 (1.06-1.1) | <0.0001 | 1.09 (1.07-1.11) | <0.0001 |
|  | BMI quartiles | Q1 (ref) | - | - | - | - | - | - |
|  |  | Q2 | 1.32 (1.09-1.59) | 0.004 | 1.29 (0.99-1.68) | 0.059 | 1.76 (1.45-2.15) | <0.0001 |
|  |  | Q3 | 2.61 (2.17-3.15) | <0.0001 | 2.35 (1.81-3.05) | <0.0001 | 2.19 (1.71-2.8) | <0.0001 |
|  |  | Q4 | 3.67 (3.05-4.42) | <0.0001 | 3.57 (2.76-4.61) | <0.0001 | 2.99 (2.38-3.77) | <0.0001 |
|  | p-value for trend |  | <0.0001 |  | <0.0001 |  | <0.0001 |  |
|  | RFM | - | 1.18 (1.16-1.2) | <0.0001 | 1.17 (1.14-1.19) | <0.0001 | 1.08 (1.06-1.09) | <0.0001 |
|  | RFM quartiles | Q1 (ref) | - | - | - | - | - | - |
|  |  | Q2 | 2.55 (2.06-3.15) | <0.0001 | 2.67 (1.95-3.66) | <0.0001 | 1.79 (1.45-2.22) | <0.0001 |
|  |  | Q3 | 5.04 (4.15-6.13) | <0.0001 | 4.18 (3.14-5.56) | <0.0001 | 2.81 (2.27-3.47) | <0.0001 |
|  |  | Q4 | 9.59 (7.87-11.69) | <0.0001 | 8.08 (6.1-10.7) | <0.0001 | 3.24 (2.52-4.16) | <0.0001 |
|  | p-value for trend |  | <0.0001 |  | <0.0001 |  | <0.0001 |  |
| Model 1 (age sex adjusted) | BMI | - | 1.09 (1.07-1.11) | <0.0001 | 1.08 (1.06-1.09) | <0.0001 | 1.08 (1.07-1.1) | <0.0001 |
|  | BMI quartiles | Q1 (ref) | - | - | - | - | - | - |
|  |  | Q2 | 1.33 (1.06-1.67) | 0.013 | 1.31 (0.98-1.76) | 0.073 | 1.71 (1.4-2.09) | <0.0001 |
|  |  | Q3 | 2.4 (1.91-3.02) | <0.0001 | 2.11 (1.58-2.82) | <0.0001 | 2.02 (1.58-2.58) | <0.0001 |
|  |  | Q4 | 3.47 (2.77-4.33) | <0.0001 | 3.25 (2.47-4.28) | <0.0001 | 2.72 (2.15-3.43) | <0.0001 |
|  | p-value for trend |  | <0.0001 |  | <0.0001 |  | <0.0001 |  |
|  | RFM | - | 1.11 (1.09-1.13) | <0.0001 | 1.1 (1.08-1.13) | <0.0001 | 1.07 (1.05-1.08) | <0.0001 |
|  | RFM quartiles | Q1 (ref) | - | - | - | - | - | - |
|  |  | Q2 | 1.88 (1.49-2.38) | <0.0001 | 2.06 (1.49-2.83) | <0.0001 | 1.7 (1.37-2.12) | <0.0001 |
|  |  | Q3 | 2.98 (2.38-3.72) | <0.0001 | 2.61 (1.93-3.53) | <0.0001 | 2.56 (2.05-3.19) | <0.0001 |
|  |  | Q4 | 4.54 (3.61-5.71) | <0.0001 | 4.17 (3.13-5.57) | <0.0001 | 2.83 (2.19-3.65) | <0.0001 |
|  | p-value for trend |  | <0.0001 |  | <0.0001 |  | <0.0001 |  |
| Model 2 (sociodemographic adjustments) | BMI | - | 1.09 (1.07-1.11) | <0.0001 | 1.07 (1.05-1.09) | <0.0001 | 1.08 (1.06-1.1) | <0.0001 |
|  | BMI quartiles | Q1 (ref) | - | - | - | - | - | - |
|  |  | Q2 | 1.38 (1.09-1.73) | 0.007 | 1.27 (0.95-1.7) | 0.105 | 1.7 (1.39-2.09) | <0.0001 |
|  |  | Q3 | 2.5 (1.98-3.17) | <0.0001 | 2.01 (1.51-2.67) | <0.0001 | 2.02 (1.57-2.6) | <0.0001 |
|  |  | Q4 | 3.48 (2.76-4.39) | <0.0001 | 3.03 (2.31-3.98) | <0.0001 | 2.69 (2.11-3.43) | <0.0001 |
|  | p-value for trend |  | <0.0001 |  | <0.0001 |  | <0.0001 |  |
|  | RFM | - | 1.1 (1.08-1.12) | <0.0001 | 1.1 (1.08-1.13) | <0.0001 | 1.07 (1.05-1.08) | <0.0001 |
|  | RFM quartiles | Q1 (ref) | - | - | - | - | - | - |
|  |  | Q2 | 1.85 (1.46-2.34) | <0.0001 | 2.02 (1.46-2.77) | <0.0001 | 1.68 (1.34-2.1) | <0.0001 |
|  |  | Q3 | 2.86 (2.28-3.58) | <0.0001 | 2.51 (1.86-3.39) | <0.0001 | 2.5 (1.99-3.13) | <0.0001 |
|  |  | Q4 | 4.25 (3.36-5.4) | <0.0001 | 4.02 (3.02-5.35) | <0.0001 | 2.73 (2.09-3.58) | <0.0001 |
|  | p-value for trend |  | <0.0001 |  | <0.0001 |  | <0.0001 |  |
| Model 3 (sociodemographic + behavioral risk factors) | BMI | - | 1.09 (1.07-1.11) | <0.0001 | 1.07 (1.05-1.09) | <0.0001 | 1.08 (1.06-1.1) | <0.0001 |
|  | BMI quartiles | Q1 (ref) | - | - | - | - | - | - |
|  |  | Q2 | 1.38 (1.09-1.73) | 0.006 | 1.27 (0.95-1.7) | 0.105 | 1.7 (1.39-2.09) | <0.0001 |
|  |  | Q3 | 2.53 (2-3.19) | <0.0001 | 2.01 (1.51-2.67) | <0.0001 | 2.03 (1.58-2.6) | <0.0001 |
|  |  | Q4 | 3.51 (2.79-4.43) | <0.0001 | 3.03 (2.3-3.97) | <0.0001 | 2.68 (2.1-3.43) | <0.0001 |
|  | p-value for trend |  | <0.0001 |  | <0.0001 |  | <0.0001 |  |
|  | RFM | - | 1.1 (1.08-1.12) | <0.0001 | 1.1 (1.08-1.13) | <0.0001 | 1.07 (1.05-1.08) | <0.0001 |
|  | RFM quartiles | Q1 (ref) | - | - | - | - | - | - |
|  |  | Q2 | 1.87 (1.48-2.36) | <0.0001 | 2 (1.45-2.75) | <0.0001 | 1.68 (1.35-2.11) | <0.0001 |
|  |  | Q3 | 2.89 (2.31-3.62) | <0.0001 | 2.5 (1.84-3.38) | <0.0001 | 2.5 (1.99-3.14) | <0.0001 |
|  |  | Q4 | 4.29 (3.38-5.44) | <0.0001 | 4.01 (3.01-5.34) | <0.0001 | 2.72 (2.08-3.55) | <0.0001 |
|  | p-value for trend |  | <0.0001 |  | <0.0001 |  | <0.0001 |  |
| Model 4 (sociodemographic + behavioral risk factors + comorbidity) | BMI | - | 1.08 (1.06-1.1) | <0.0001 | 1.05 (1.04-1.07) | <0.0001 | 1.07 (1.05-1.09) | <0.0001 |
|  | BMI quartiles | Q1 (ref) | - | - | - | - | - | - |
|  |  | Q2 | 1.32 (1.05-1.66) | 0.016 | 1.16 (0.87-1.56) | 0.32 | 1.69 (1.38-2.07) | <0.0001 |
|  |  | Q3 | 2.34 (1.85-2.96) | <0.0001 | 1.7 (1.27-2.27) | <0.0001 | 1.88 (1.47-2.42) | <0.0001 |
|  |  | Q4 | 3.01 (2.39-3.81) | <0.0001 | 2.33 (1.76-3.08) | <0.0001 | 2.33 (1.82-2.98) | <0.0001 |
|  | p-value for trend |  | <0.0001 |  | <0.0001 |  | <0.0001 |  |
|  | RFM | - | 1.09 (1.07-1.11) | <0.0001 | 1.07 (1.05-1.1) | <0.0001 | 1.06 (1.04-1.07) | <0.0001 |
|  | RFM quartiles | Q1 (ref) | - | - | - | - | - | - |
|  |  | Q2 | 1.74 (1.37-2.21) | <0.0001 | 1.78 (1.29-2.46) | <0.0001 | 1.62 (1.29-2.02) | <0.0001 |
|  |  | Q3 | 2.59 (2.06-3.26) | <0.0001 | 2 (1.47-2.72) | <0.0001 | 2.29 (1.82-2.88) | <0.0001 |
|  |  | Q4 | 3.58 (2.8-4.58) | <0.0001 | 3 (2.24-4.01) | <0.0001 | 2.26 (1.72-2.98) | <0.0001 |
|  | p-value for trend |  | <0.0001 |  | <0.0001 |  | <0.0001 |  |

RFM = Relative fat mass, BMI = body mass index, OR = odds ratio

**Table 4.** Association of relative fat mass (RFM) and body mass index (BMI) with cardiometabolic risk factor in male population.

|  |  |  | Hypertension |  | Diabetes |  | Dyslipidemia |  |
|  | Variable | Category | OR | p-value | OR | p-value | OR | p-value |
|---|---|---|---|---|---|---|---|---|
| Crude | BMI | - | 1.12 (1.1-1.13) | <0.0001 | 1.1 (1.08-1.12) | <0.0001 | 1.16 (1.14-1.19) | <0.0001 |
|  | BMI quartiles | Q1 (ref) | - | - | - | - | - | - |
|  |  | Q2 | 1.52 (1.24-1.87) | <0.0001 | 1.53 (1.14-2.05) | 0.005 | 2.3 (1.9-2.78) | <0.0001 |
|  |  | Q3 | 2.38 (1.93-2.94) | <0.0001 | 1.88 (1.41-2.52) | <0.0001 | 3.88 (3.11-4.85) | <0.0001 |
|  |  | Q4 | 3.44 (2.8-4.22) | <0.0001 | 3.75 (2.84-4.94) | <0.0001 | 4.82 (3.84-6.04) | <0.0001 |
|  | p-value for trend |  | <0.0001 |  | <0.0001 |  | <0.0001 |  |
|  | RFM | - | 1.17 (1.14-1.19) | <0.0001 | 1.15 (1.13-1.18) | <0.0001 | 1.12 (1.1-1.13) | <0.0001 |
|  | RFM quartiles | Q1 (ref) | - | - | - | - | - | - |
|  |  | Q2 | 2.05 (1.64-2.57) | <0.0001 | 1.57 (1.12-2.21) | 0.009 | 2.05 (1.69-2.48) | <0.0001 |
|  |  | Q3 | 3.57 (2.88-4.43) | <0.0001 | 2.94 (2.14-4.03) | <0.0001 | 3.01 (2.44-3.73) | <0.0001 |
|  |  | Q4 | 7.15 (5.78-8.86) | <0.0001 | 5.33 (3.92-7.23) | <0.0001 | 4.21 (3.33-5.31) | <0.0001 |
|  | p-value for trend |  | <0.0001 |  | <0.0001 |  | <0.0001 |  |
| Model 1 (age sex adjusted) | BMI | - | 1.13 (1.11-1.15) | <0.0001 | 1.12 (1.09-1.14) | <0.0001 | 1.16 (1.14-1.19) | <0.0001 |
|  | BMI quartiles | Q1 (ref) | - | - | - | - | - | - |
|  |  | Q2 | 1.51 (1.2-1.91) | 0.001 | 1.48 (1.09-2.02) | 0.013 | 2.3 (1.9-2.78) | <0.0001 |
|  |  | Q3 | 2.71 (2.16-3.39) | <0.0001 | 2.01 (1.48-2.72) | <0.0001 | 3.88 (3.11-4.86) | <0.0001 |
|  |  | Q4 | 3.94 (3.12-4.97) | <0.0001 | 4.14 (3.12-5.49) | <0.0001 | 4.82 (3.85-6.03) | <0.0001 |
|  | p-value for trend |  | <0.0001 |  | <0.0001 |  | <0.0001 |  |
|  | RFM | - | 1.13 (1.1-1.15) | <0.0001 | 1.11 (1.09-1.14) | <0.0001 | 1.12 (1.1-1.14) | <0.0001 |
|  | RFM quartiles | Q1 (ref) | - | - | - | - | - | - |
|  |  | Q2 | 1.85 (1.46-2.35) | <0.0001 | 1.37 (0.97-1.95) | 0.075 | 2.12 (1.74-2.58) | <0.0001 |
|  |  | Q3 | 2.82 (2.24-3.55) | <0.0001 | 2.23 (1.61-3.1) | <0.0001 | 3.23 (2.59-4.03) | <0.0001 |
|  |  | Q4 | 4.9 (3.86-6.21) | <0.0001 | 3.44 (2.5-4.74) | <0.0001 | 4.69 (3.66-6.02) | <0.0001 |
|  | p-value for trend |  | <0.0001 |  | <0.0001 |  | <0.0001 |  |
| Model 2 (sociodemographic adjustement) | BMI | - | 1.13 (1.11-1.15) | <0.0001 | 1.11 (1.09-1.13) | <0.0001 | 1.16 (1.13-1.18) | <0.0001 |
|  | BMI quartiles | Q1 (ref) | - | - | - | - | - | - |
|  |  | Q2 | 1.54 (1.21-1.95) | 0 | 1.4 (1.02-1.91) | 0.037 | 2.23 (1.84-2.7) | <0.0001 |
|  |  | Q3 | 2.76 (2.18-3.48) | <0.0001 | 1.86 (1.37-2.52) | <0.0001 | 3.7 (2.95-4.64) | <0.0001 |
|  |  | Q4 | 3.98 (3.14-5.05) | <0.0001 | 3.77 (2.83-5.04) | <0.0001 | 4.68 (3.73-5.87) | <0.0001 |
|  | p-value for trend |  | <0.0001 |  | <0.0001 |  | <0.0001 |  |
|  | RFM | - | 1.13 (1.1-1.15) | <0.0001 | 1.11 (1.08-1.13) | <0.0001 | 1.12 (1.1-1.14) | <0.0001 |
|  | RFM quartiles | Q1 (ref) | - | - | - | - | - | - |
|  |  | Q2 | 1.86 (1.47-2.37) | <0.0001 | 1.29 (0.91-1.84) | 0.155 | 2.03 (1.67-2.47) | <0.0001 |
|  |  | Q3 | 2.82 (2.24-3.56) | <0.0001 | 2.07 (1.48-2.91) | <0.0001 | 3.1 (2.48-3.88) | <0.0001 |
|  |  | Q4 | 4.92 (3.89-6.23) | <0.0001 | 3.19 (2.3-4.41) | <0.0001 | 4.61 (3.57-5.95) | <0.0001 |
|  | p-value for trend |  | <0.0001 |  | <0.0001 |  | <0.0001 |  |
| Model 3 (sociodemographic + behavioral risk factors) | BMI | - | 1.13 (1.11-1.15) | <0.0001 | 1.11 (1.08-1.13) | <0.0001 | 1.16 (1.13-1.19) | <0.0001 |
|  | BMI quartiles | Q1 (ref) | - | - | - | - | - | - |
|  |  | Q2 | 1.51 (1.19-1.92) | 0.001 | 1.42 (1.03-1.94) | 0.03 | 2.3 (1.9-2.79) | <0.0001 |
|  |  | Q3 | 2.71 (2.14-3.42) | <0.0001 | 1.87 (1.38-2.55) | <0.0001 | 3.85 (3.08-4.82) | <0.0001 |
|  |  | Q4 | 3.92 (3.07-5) | <0.0001 | 3.75 (2.8-5.03) | <0.0001 | 4.77 (3.8-5.99) | <0.0001 |
|  | p-value for trend |  | <0.0001 |  | <0.0001 |  | <0.0001 |  |
|  | RFM | - | 1.13 (1.1-1.15) | <0.0001 | 1.11 (1.08-1.13) | <0.0001 | 1.12 (1.1-1.14) | <0.0001 |
|  | RFM quartiles | Q1 (ref) | - | - | - | - | - | - |
|  |  | Q2 | 1.84 (1.45-2.34) | <0.0001 | 1.29 (0.91-1.85) | 0.158 | 2.06 (1.7-2.51) | <0.0001 |
|  |  | Q3 | 2.81 (2.23-3.55) | <0.0001 | 2.05 (1.46-2.89) | <0.0001 | 3.12 (2.49-3.9) | <0.0001 |
|  |  | Q4 | 4.9 (3.85-6.24) | <0.0001 | 3.14 (2.26-4.37) | <0.0001 | 4.6 (3.56-5.94) | <0.0001 |
|  | p-value for trend |  | <0.0001 |  | <0.0001 |  | <0.0001 |  |
| Model 4 (sociodemographic + behavioral risk factors + comorbidity) | BMI | - | 1.11 (1.09-1.13) | <0.0001 | 1.08 (1.06-1.1) | <0.0001 | 1.14 (1.12-1.17) | <0.0001 |
|  | BMI quartiles | Q1 (ref) | - | - | - | - | - | - |
|  |  | Q2 | 1.37 (1.08-1.74) | 0.01 | 1.23 (0.9-1.67) | 0.198 | 2.23 (1.84-2.7) | <0.0001 |
|  |  | Q3 | 2.34 (1.84-2.96) | <0.0001 | 1.43 (1.05-1.96) | 0.025 | 3.57 (2.85-4.46) | <0.0001 |
|  |  | Q4 | 3.09 (2.41-3.97) | <0.0001 | 2.67 (1.98-3.6) | <0.0001 | 4.04 (3.21-5.08) | <0.0001 |
|  | p-value for trend |  | <0.0001 |  | <0.0001 |  | <0.0001 |  |
|  | RFM | - | 1.11 (1.08-1.13) | <0.0001 | 1.07 (1.05-1.1) | <0.0001 | 1.11 (1.09-1.13) | <0.0001 |
|  | RFM quartiles | Q1 (ref) | - | - | - | - | - | - |
|  |  | Q2 | 1.71 (1.35-2.17) | <0.0001 | 1.11 (0.77-1.61) | 0.571 | 2 (1.65-2.43) | <0.0001 |
|  |  | Q3 | 2.48 (1.96-3.14) | <0.0001 | 1.63 (1.14-2.32) | 0.007 | 2.87 (2.3-3.59) | <0.0001 |
|  |  | Q4 | 3.96 (3.09-5.09) | <0.0001 | 2.14 (1.52-3.02) | <0.0001 | 3.82 (2.95-4.95) | <0.0001 |
|  | p-value for trend |  | <0.0001 |  | <0.0001 |  | <0.0001 |  |

RFM = Relative fat mass, BMI = body mass index, OR = odds ratio

When analyzed across quartiles, higher quartiles of both RFM and BMI showed progressively higher odds of all outcomes compared with the lowest quartile in all populations (Table 2). For RFM, participants in the highest quartile (Q4) had substantially higher odds of diabetes (overall OR: 3.97 [2.68–5.87]; females: 3.00 [2.24–4.01]; males: 2.14 [1.52–3.02]), hypertension (overall: 6.50 [4.77–8.85]; females: 3.58 [2.80–4.58]; males: 3.96 [3.09–5.09]), and dyslipidemia (overall: 5.31 [3.97–7.17]; females: 2.26 [1.72–2.98]; males: 3.82 [2.95–4.95]), with all p-value for trend<0.0001. Similarly, for BMI, Q4 was associated with higher odds of diabetes (overall OR: 2.64 [2.17–3.22]; females: 2.33 [1.76–3.08]; males: 2.67 [1.98–3.60]), hypertension (overall: 3.17 [2.67–3.76]; females: 3.01 [2.39–3.81]; males: 3.09 [2.41–3.97]), and dyslipidemia (overall: 3.08 [2.60–3.66]; females: 2.33 [1.82–2.98]; males: 4.04 [3.21–5.08]), with all p-value for trend <0.0001. Similar associations were observed for other lipid disorders (Supplementary Table 8 to 10).

The RCS analysis revealed that RFM had a non-linear relationship with diabetes, hypertension, and dyslipidemia (all p-nonlinear < 0.05) (Figure 2). In the overall population, the relationship between RFM and all three outcomes was nearly exponential; higher values of RFM were associated with increased OR for the outcomes. In females, while the relationship between RFM and diabetes was nearly exponential, the associations with hypertension and dyslipidemia were approximately sigmoid, with flatter slopes at low and high values of RFM and stronger increases at intermediate levels. In males, the relationship between RFM and diabetes and hypertension were almost sigmoid, while for dyslipidemia the odds ratio plateaued at higher values of RFM after a nearly exponential increase. The relationship between RFM and other lipid disorders was similar to its relationship with dyslipidemia (Supplementary Figure 1). BMI also showed a non-linear relationship with all outcomes (all p-nonlinear < 0.05) (Supplementary Figures 2 and 3).

**Figure 2.**
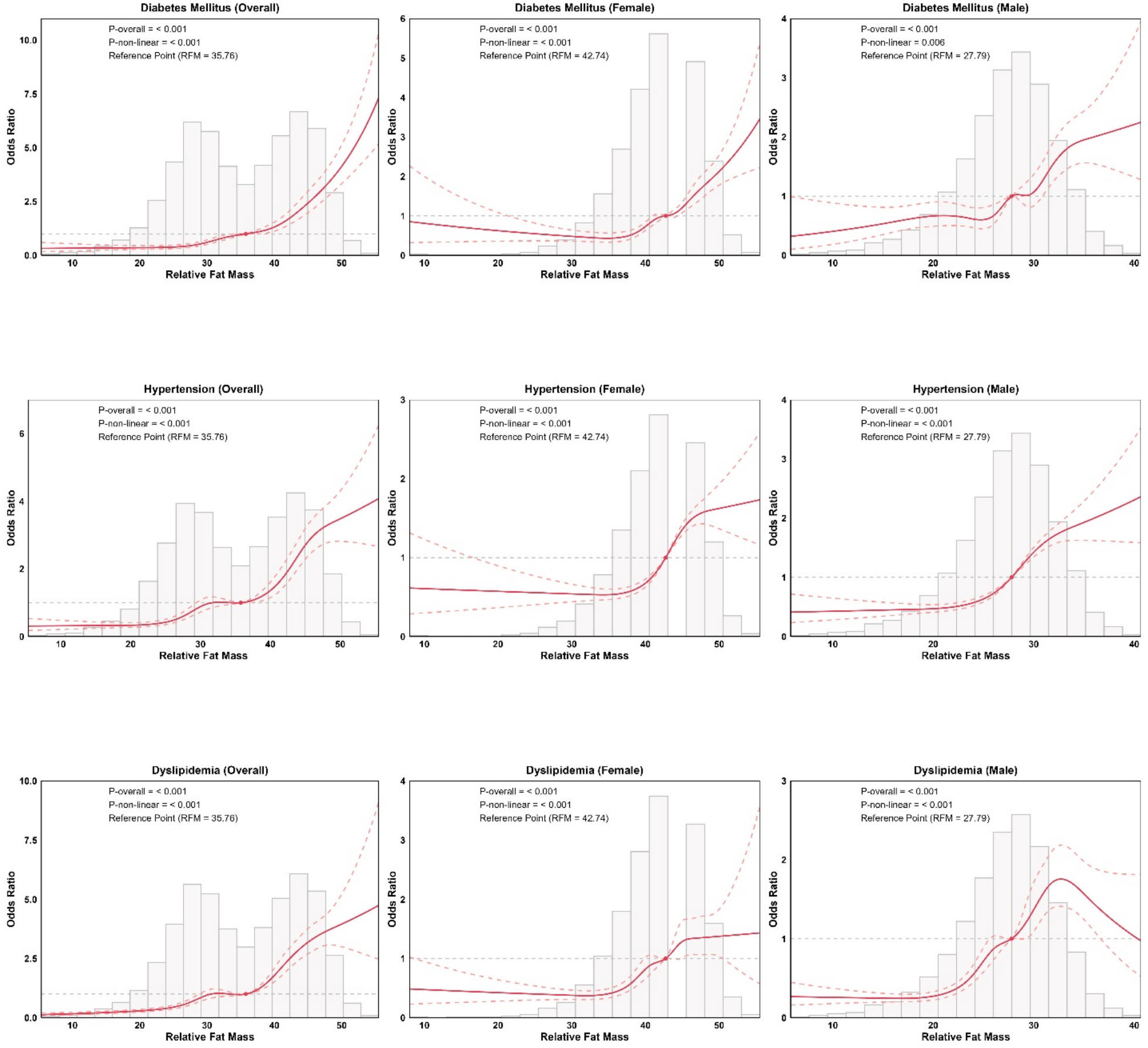
Association between relative fat mass (RFM) and cardiometabolic risk factors in overall, male, and female population using restricted cubic spline.

**Figure 3.**
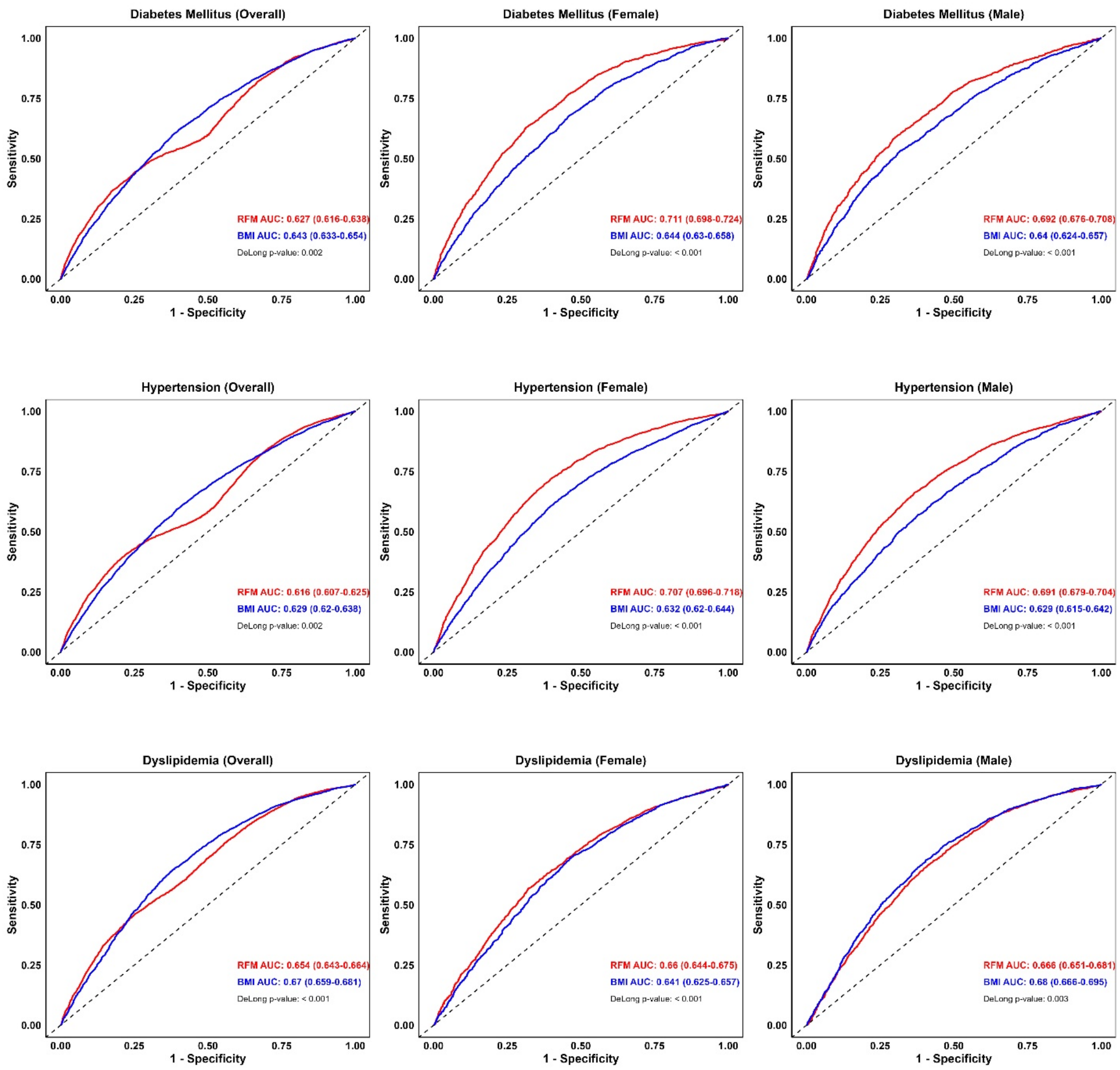
Comparison of discriminative performance of relative fat mass (RFM) and body mass index (BMI) for cardiometabolic risk factors in overall, male, and female population.

### Discriminative performance of RFM and BMI

The AUC values, optimal clinical cut-offs, sensitivity, and specificity for RFM and BMI in distinguishing all outcomes are provided in the Supplementary Table 11. In the overall population, the discriminative performance of RFM was consistently significantly worse than that of BMI, and both measures had AUC values <0.70 for all outcomes (Figure 3 and Supplementary Figure 4). However, in the female population, the AUC of RFM was higher than that of BMI and reached an acceptable level for diabetes (0.71 [0.70–0.72] vs 0.64 [0.63–0.66]) and hypertension (0.71 [0.70–0.72] vs 0.63 [0.62–0.64]), corresponding to optimal cut-off values of 44.3 for diabetes and 42.8 for hypertension. Similarly, in the male population, a comparable pattern was observed (diabetes: 0.69 [0.68–0.71] vs 0.64 [0.63–0.66]; hypertension: 0.69 [0.68–0.71] vs 0.63 [0.62–0.64]), with near-acceptable discriminative performance for RFM and optimal clinical cut-off values of 29.5 for diabetes and 28.1 for hypertension. In both females and males, the AUC values of RFM for dyslipidemia were approximately 0.66 and similar to those of BMI, with both showing poor clinical performance. A similar pattern was observed for other lipid disorders in both sexes, with all AUC values for RFM and BMI remaining below 0.70 (Supplementary Figure 4).

## Discussion

In this nationally representative study of Iranian adults, higher RFM was associated with greater odds of diabetes, hypertension, and dyslipidemia, with the associations showing non-linear patterns. Overall, RFM and BMI demonstrated broadly comparable associations with CRFs; however, RFM provided better discrimination than BMI for diabetes and hypertension in both female and male, whereas neither index showed clinically acceptable discrimination for dyslipidemia. RFM was generally higher among women, older adults, and individuals with lower educational attainment, highlighting important demographic and socioeconomic differences in adiposity-related risk. These findings suggest that RFM, which requires only height and waist circumference, may be a practical complementary screening measure for identifying adults at increased risk of diabetes and hypertension, particularly in primary healthcare and resource-limited settings. Nevertheless, its use in national screening guidelines should be preceded by external validation of the proposed sex-specific thresholds and assessment of its incremental value beyond established measures such as waist circumference.

The mean RFM values observed in our study (females: 41.8; males: 27.3) are slightly higher than those reported in the 1999–2004 dataset of National Health and Nutrition Examination Survey (NHANES)-based derivation (1999-2004 and 2005-2006 data) study by Woolcott and Bergman (approximately 39.5 in women and 25.1 in men)[13], likely reflecting population-level differences in central adiposity between Iranian and American adults. In the Tehran Lipid and Glucose Study (TLGS), the only prior study using RFM in an Iranian population, mean RFM was approximately 39.6 in females and 24.2 in males[26]. The higher values in our nationally representative sample may reflect the broader geographic and socioeconomic diversity captured by the STEPS survey[27]. Consistent with the structure of the RFM formula, RFM was substantially higher in females than in males, reflecting physiological sex-based differences in body fat percentage[28]. RFM also increased with age and was higher among individuals with lower education, consistent with well-established epidemiological patterns of adiposity[29, 30].

The correlation between RFM and BMI in our study was moderate in the overall population (R² = 0.57) but stronger when examined separately in males (R² = 0.75) and females (R² = 0.69). This pattern likely reflects the structural properties of the RFM formula itself: the addition of 12 units for females shifts female RFM values into a higher range than males with equivalent anthropometrics, while BMI contains no sex-specific offset[13]. When both sexes are pooled, this creates two partially overlapping subpopulations with different intercepts, which attenuates the overall correlation, a form of within-group confounding resolved by sex-stratified analysis [13]. Within each sex, RFM and BMI share a stronger linear relationship because this source of between-group variability is removed. The R² values in our sex-stratified analyses are broadly comparable to those reported in validation studies in Mexican (R² = 0.84 with DXA) and Korean populations, though direct comparison is limited because those studies examined the correlation of RFM with DXA-measured body fat percentage rather than with BMI[31, 32].

Both RFM and BMI demonstrated significant, positive, and non-linear associations with all three cardiometabolic outcomes. Restricted cubic spline analysis revealed that the odds of diabetes, hypertension, and dyslipidemia increased steeply at higher RFM levels, with the shape varying by sex: a near-exponential pattern was observed in the overall population, whereas sigmoid-like relationships were noted for hypertension and dyslipidemia in females, suggesting a plateau effect at the extremes. These patterns are consistent with the biological understanding that the relationship between adiposity and CRFs is not uniform across the entire body fat spectrum[33–35], and are in line with similar non-linear trends reported in NHANES-based studies examining RFM in relation to CVD and CKD[36]. In fully adjusted models, participants in the highest RFM quartile had markedly elevated odds of all outcomes (e.g., OR for hypertension: 6.50 [4.77–8.85] in the overall population), with all p-values for trend below 0.0001. These associations persisted after sequential covariate adjustment, underscoring their robustness.

Our findings for diabetes are consistent with a recent pooled analysis of 598,883 adults from 82 low- and middle-income countries, in which RFM also demonstrated higher discriminative performance than BMI in both females and males[15]. Notably, that study was restricted to individuals with a BMI of 18.5–29.9 kg/m², whereas our analysis included participants across the full BMI range. Our study showed in contrast to its performance for diabetes and hypertension, RFM did not demonstrate superior discriminative ability for dyslipidemia in our study, with AUC values of approximately 0.66 in both sexes, comparable to those of BMI and below the 0.70 threshold for clinically acceptable discrimination. This finding may reflect the multifactorial etiology of dyslipidemia, which is influenced by dietary composition, genetic factors, and medication use, in addition to adiposity[37, 38]. It is also noteworthy that the prevalence of dyslipidemia in our study population was high (80.1% overall), which may have reduced the discriminative ability of any single anthropometric marker due to limited outcome heterogeneity.

The optimal RFM cut-off values identified in our study, 44.3 for diabetes and 42.8 for hypertension in females, and 29.5 and 28.1 in males, respectively, provide population-specific thresholds that could inform screening strategies. These values are notably higher than the RFM cutoffs proposed by Woolcott and Bergman for diagnosing obesity based on all-cause mortality in the NHANES 1999 to 2014 sample (40 for women and 30 for men)[39], a difference that likely reflects both the higher absolute RFM values in the Iranian population and the distinct clinical endpoints considered. Given that these cut-offs were derived from a single cross-sectional survey using Youden’s index, they should be considered preliminary and require external validation in independent Iranian cohorts before clinical implementation. Prospective studies, including those using data from the TLGS and other Iranian cohort registries, would be particularly valuable for refining these thresholds and assessing their prognostic utility.

The finding that RFM consistently outperformed BMI for diabetes and hypertension has important public health implications for Iran. Iran’s primary healthcare system relies heavily on community health workers in rural and underserved areas[40], who frequently use BMI for routine screening. The RFM formula requires only height and waist circumference, measurements as simple to obtain as those for BMI, yet provides a direct estimate of body fat percentage rather than a weight-for-height ratio. Given the high prevalence of diabetes and hypertension in Iran[41, 42], incorporating RFM into national screening protocols could improve early identification of at-risk individuals without additional cost or equipment. Importantly, the TLGS cohort study found that although RFM was significantly associated with incident type 2 diabetes over 14 years of follow-up, it did not outperform waist circumference alone[26]. Our study compared RFM with BMI, not waist circumference, and the results suggest that RFM adds value specifically relative to BMI. Whether RFM provides incremental value beyond waist circumference alone warrants further investigation.

This study has several strengths. To our knowledge, this is the first nationally representative study to evaluate the association of RFM with major CRFs and compare its discriminative performance with BMI in the Iranian population. The large sample size and nationally representative design of the STEPS 2021 survey improve the generalizability of our findings. In addition, anthropometric, blood pressure, and laboratory measurements were collected using standardized protocols, and survey weights were applied to account for the complex sampling design and non-response. Furthermore, we evaluated the associations of RFM and BMI using several complementary approaches, including multivariable-adjusted regression models, sex-stratified analyses, restricted cubic spline regression, and ROC analysis. This allowed us to investigate both linear and non-linear associations and directly compare the discriminative performance of RFM and BMI for different cardiometabolic outcomes.

Despite these strengths, several limitations should be acknowledged. First, the cross-sectional design precludes causal inferences; longitudinal studies are needed to determine whether higher RFM independently predicts incident cardiometabolic conditions in Iranians. Second, the RFM formula was developed and validated against DXA in an American population, and its accuracy in estimating actual body fat has not been formally validated in Iranian adults. Given the observed distributional differences, a DXA validation study in this population is warranted. Third, residual confounding from unmeasured variables, such as dietary patterns and genetic predisposition, cannot be excluded. Finally, the very high prevalence of dyslipidemia (80.1%) may have attenuated the ability to detect meaningful differences in discriminative performance for this outcome.

## Conclusions

This study demonstrated that RFM is non-linearly associated with CRFs. The discriminative performance of RFM for classifying diabetes and hypertension was higher than that of BMI in both female and male populations. RFM also showed clinically acceptable discrimination for these outcomes, with optimal cut-off values of 44.3 for diabetes and 42.8 for hypertension in females, and 29.5 for diabetes and 28.1 for hypertension in males. Given its simplicity and ease of calculation in clinical settings, RFM may be considered a potentially cost-effective tool for screening diabetes and hypertension, particularly in low-resource settings in Iran, while taking into account differences by sex, age group, and educational level. Further studies on the longitudinal association of RFM with these outcomes, as well as cost-effectiveness analyses, are warranted in this context.

## Declarations

## Data Availability

The data that support the findings of the present study are available from the corresponding author upon reasonable request.

## Acknowledgments

This study was conducted as the MD thesis project of Dr. Sarah Bostani. We sincerely appreciate the contributions of our colleagues at the Non-Communicable Diseases Research Center (NCDRC) and the Endocrinology and Metabolism Research Institute (EMRI), Tehran University of Medical Sciences.

## Author contribution

Conceptualization: Mahnaz Pejman Sani, Ozra Tabatabaei-Malazy.

Methodology: Ali Golestani, Samaneh Akbarpour

Formal analysis: Ali Golestani

Validation: Samaneh Akbarpour

Investigation: Shahrzad Mohseni

Writing – original draft: Sarah Bostani, Iman Kiani

Project administration: Mahnaz Pejman Sani, Ozra Tabatabaei-Malazy.

Writing – review & editing: Shahrzad Mohseni, Ali Golestani.

SB and AG: contributed equally as first authors.

MPS and OTM: contributed equally as correspondence authors.

## Financial Disclosure

The author(s) received no specific funding for this work.

## Competing Interests

The authors have declared that no competing interests exist.

## AI declaration

ChatGPT was used as a language-editing tool to enhance the clarity, readability, and overall flow of the manuscript.

## Notes

### Author Declarations

Ethical approval for this study was obtained from the Ethics Committee of the Endocrine and Metabolism Research Institute, Tehran University of Medical Sciences, Tehran, Iran (Ethics ID: IR.TUMS.EMRI.REC.1404.018). The study was conducted in accordance with the Declaration of Helsinki. All participants were informed about the objectives and procedures of the survey before participation. Participation was entirely voluntary, and written informed consent was obtained from all participants or, where applicable, from their legal guardians

